# A Method for Analyzing Public Centers for Medicare & Medicaid Services Deficiency Narratives with Natural Language Processing

**DOI:** 10.64898/2026.12.15.26370580

**Authors:** Sean S. Michael, Matt Artz, Thomas Walton, Thomas Kress, Nana Aidoo, Shari Ling

## Abstract

**Objective:** To describe a method of converting public regulatory citation records into question-specific, source-traceable datasets for health services research.

**Study Setting and Design:** This methodological demonstration used Centers for Medicare & Medicaid Services (CMS) hospital deficiency narratives (2010-2026) and applied a sequential pipeline of deterministic filtering, constrained large language model (LLM) scoring, human-approved thresholding, and summarization to an illustrative use case of emergency department (ED) boarding. Primary outcomes were model-assigned relevance classifications.

**Data Sources and Analytic Sample.:** We analyzed secondary public CMS data from approximately 279,880 hospital citations. A deterministic stage restricted records to those describing a patient in an ED. An LLM scored only those records. Evaluation used 76 human-annotated actual records: 30 ED-related and 46 confusion/look-alikes.

**Principal Findings:** The deterministic stage correctly classified all 30 ED-related records (recall 1.000, 95% CI 0.886–1.000) and misclassified 5 of 46 non-ED records (precision 0.857, 95% CI 0.706–0.937; F1 0.923), selecting 27,665 records (9.9%) as ED-related. LLM scoring identified 600 records (2.2%) with relevance ≥0.8 for boarding. Final LLM summarization was demonstrated using all 21 records from 2025 with relevance scores ≥0.9.

**Conclusions:** This multi-stage approach combines deterministic natural language processing with LLM scoring to support reproducible, modular, versioned, source-traceable regulatory and health services research that humans can validate.

**What is known on this topic:**

- Structured CMS survey data have supported extensive research, but the evidence-rich free text narratives underlying deficiency citations remain difficult to analyze at scale.
- Prior narrative studies have largely used manual coding of nursing home reports or narrow reviews of convenience samples, rather than reusable, topic-agnostic pipelines.
- Large language models (LLMs) create novel research opportunities, but methods must be traceable and incorporate human review.

**What this study found:**

- A deterministic stage 1 narrowed all hospital deficiency narratives to a source-traceable subgroup of candidates of interest, without sending the full corpus to a large language model.
- Stage 2 used an LLM to score each candidate’s relevance to the question of interest. Stage 3 demonstrated LLM summarization to improve efficiency of record selection for full-text human review.
- Researchers can replace rules, labels, score definitions, thresholds, and summary instructions, while retaining provenance and approval controls, to apply this method to novel questions answerable with CMS survey data.

## Introduction

The Centers for Medicare & Medicaid Services (CMS) Form CMS-2567, Statement of Deficiencies and Plan of Correction, record findings from surveys determining compliance with federal health and safety standards required for participation in the Medicare and Medicaid programs.^1^ If an investigation reveals noncompliance with federal requirements, surveyors (sometimes federal investigators but more commonly state surveyors operating on behalf of CMS) document the evidence supporting each cited deficiency in narrative form. CMS treats the form as publicly releasable after the provider receives it. In March 2026, CMS expanded its Quality, Certification & Oversight Reports (QCOR) website (https://qcor.cms.gov) to include downloadable full-text of statements of deficiencies for multiple provider types, including more than 15 years of hospital citations.^2–4^ The corpus links structured survey fields to heterogeneous free text narratives derived from observations, interviews, record review, and policy review, which follow a structured survey process.^5^

Hand-searching the full QCOR dataset remains impractical at scale. Researchers have long used structured survey and certification data to study ownership structure, payment, staffing, enforcement, and oversight policy.^6–13^ These studies generally describe citation counts, tags severity, and provider characteristics, which abstract away the concrete events and failures described in narrative free text. A smaller literature has analyzed narratives themselves, including the Government Accountability Office’s manual coding of 400 nursing home abuse narratives^14^ and content-analytic studies of advance directives, nursing surveillance, psychotropic medications, infection control, and cardiopulmonary resuscitation.^15–19^ Emerging work has applied natural language processing (NLP) to nursing home CMS-2567 datasets.^20,21^ All prior studies of which we are aware have been provider-specific, topically narrow, and/or dependent on convenience sampling and idiosyncratic manual review. Contemporary large language models (LLMs) and NLP libraries now make full text analysis accessible to researchers, policymakers, and quality professionals, targeting human review to specific questions of interest.

This Methods Brief describes a question-agnostic, environment-neutral pipeline for turning public QCOR text extracts into human-reviewable evidence sets. Consistent with CMS focus on patient safety, we piloted this approach to select records related to boarding admitted patients in hospital emergency departments (EDs), given the significant negative impact of that practice on cost and quality.^22,23^ A multi-gate pipeline was well suited to this question because of two related challenges. First, citations related to ED care represent a common subset of hospital deficiencies but are not reliably identifiable with structured survey metadata alone. Some survey tags are specific to emergency care (e.g., Emergency Services Condition of Participation or Emergency Medical Treatment and Labor Act [EMTALA]), but deficiencies in an ED may also be tagged under the more general regulatory taxonomy (e.g., nursing services or patient rights). Second, boarding is a specific hospital operational practice, distinct from the broader concept of crowding,^23,24^ and it may be described in varied terms. However, it is defined by a discrete sequence of events in which an admission decision occurs, but physical movement out of the ED is delayed. Heterogeneity in descriptions of this concept suggested that detection with an LLM would be more feasible at scale than with deterministic filters. Our objective was not to estimate national boarding prevalence, infer causality, or automate a regulatory evaluation or conclusion. It was to use unstructured free text data, already publicly available, to demonstrate a sequence of human-gated narrowing, scoring, and review that can be adapted to this and other health services questions.

## Methods

### Study design and source data

We conducted a methodological demonstration using the public QCOR hospital export available July 2026,^2^ which CMS extracts from their Centralized Data Repository. The extract covered 2010 through quarter 1, 2026 and contained approximately 279,880 rows and 18 source fields (approximately 856 million characters and 134 million whitespace-delimited words). Rows are not equivalent to unique hospital surveys; one survey may contribute multiple citation rows. The export included the full text of the Form CMS-2567 deficiency narrative, based upon a structured survey process.^5^

The design separated four analytic stages with three human control points (Table 1 and Figure 1). Each stage produced a durable artifact with a stable source identifier, schema and rule versions, checksums, and status fields. The full environment-neutral contract and pseudocode appear in Supporting Information Appendix S1.

**Figure 1.**
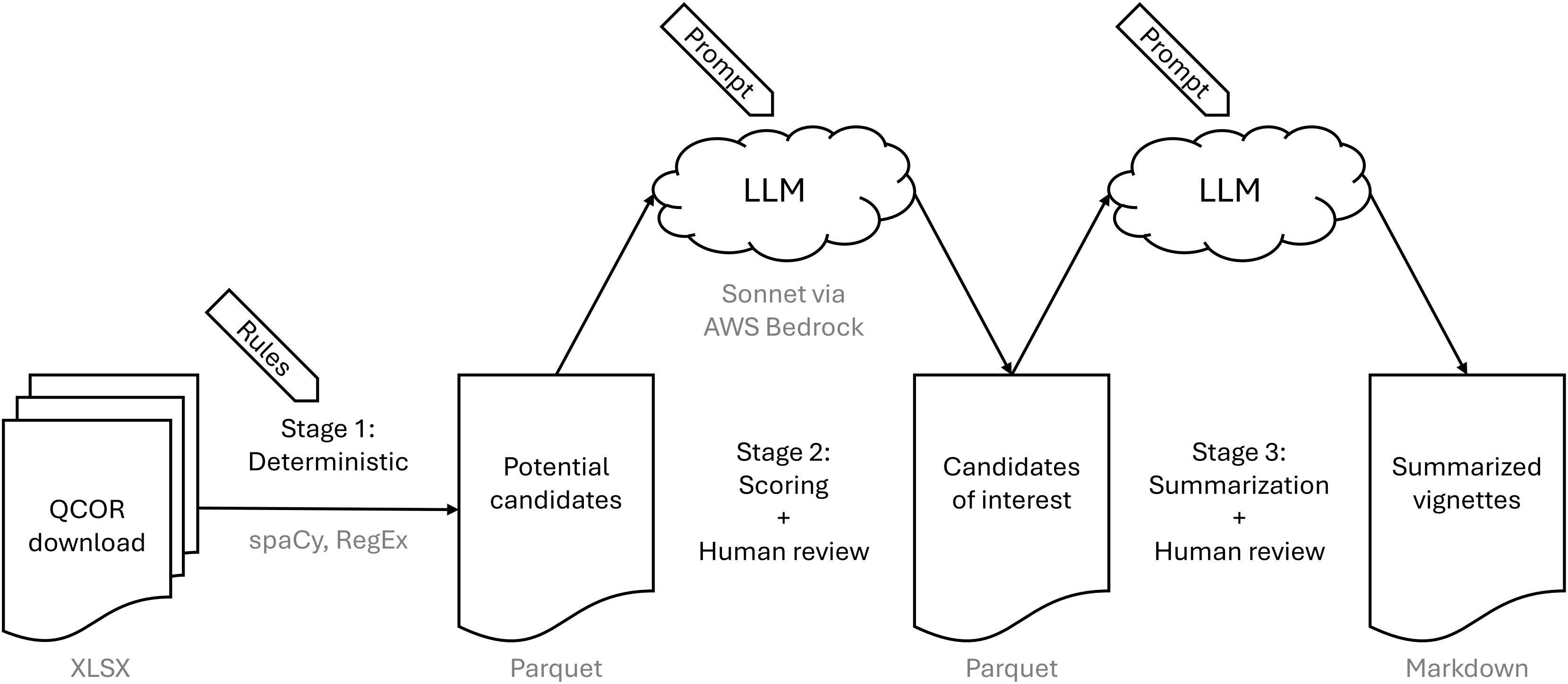
Generalized multi-gate workflow for analysis of public CMS deficiency narratives. The workflow narrows the corpus before each model call. Human labels validate the deterministic gate and score threshold, while human reviewers verify source-bound summaries. CMS: Centers for Medicare & Medicaid Services; LLM: large language model; QCOR: Quality, Certification and Oversight Reports.

**Table 1.** Generalized multi-gate pipeline for public regulatory narratives.

| **Stage** | **Input and purpose** | **Output** | **Required controls** |
|---|---|---|---|
| 0. Canonical ingestion | Public QCOR workbook; retain source fields and ordered narrative components; create stable identifier. | Checksum-bound Parquet records and adjacent metadata. | Schema validation; source/data-cut manifest; input/output checksums; no model call. |
| 1. Deterministic gate | Question-specific terms plus context guards; select a high-recall setting or construct subset. | Full selected records, rule version, and matched rule identifiers. | Human reference-set evaluation; interpretable rules; explicit approval before promotion. |
| 2. Relevance scoring and thresholding | Send only gate-selected records for constrained numeric scoring; evaluate thresholds separately. | Nullable relevance score, status, and analyst-approved review queue. | Versioned prompt/model; resumable checkpoints; null failures; holdout evaluation; checksum-bound approval. |
| 3. Source-bound synthesis | Send only approved queue records to a separate synthesis task. | Plain-language vignette linked to the original narrative. | No invented details or unsupported causality; identifiers outside generated text; human verification. |

*Abbreviations: QCOR: Quality, Certification and Oversight Reports.*

### Multi-gate design

#### Stage 0: Canonical ingestion and provenance

QCOR does not currently provide an application programming interface (API). Therefore, stage 0 ingested the .xlsx-formatted workbook and prepared it for analysis. This stage made no model calls and used no external storage or API.

#### Stage 1: Clinical setting-specific deterministic gate

Stage 1 narrowed the entire hospital dataset to only the setting of interest (ED care, in this case). While technologically feasible, vectorizing and indexing the entire corpus of textual data in QCOR seemed potentially beyond the financial and infrastructure resources of many researchers, journalists, or clinicians. Therefore, stage 1 constrained the more expensive stage 2 model call to include only ED-related citations.

A spaCy pipeline used a sentencizer, phrase and token matchers, and regular-expression context guards.^25^ Versioned rules (see Appendix S1.4) recognized ED setting and regulatory terms near a reference to a patient. Rules rejected negated ED references, generic administrative uses of emergency terms, and contexts such as emergency power, preparedness, or fire egress. The output retained the complete source record and added the selection status, rule version, and matched rule identifiers.

The first gate deliberately did not search for boarding, duration, capacity, or harm. Those constructs are more nuanced and require context, so they were reserved for subsequent stages of LLM evaluation. The objective was a high-recall, interpretable identification of the ED setting while preventing a broader clinical question from becoming an unvalidated keyword query.

#### Stage 2: Question-specific relevance scoring

Stage 2 used LLM scoring to estimate the relevance of each ED record to the concept of boarding. Only stage 1-selected records were sent through a CMS-managed Amazon Bedrock endpoint.^26^ We used Claude Sonnet 4.6 (Anthropic, San Francisco, CA), temperature 0, and a versioned prompt requesting exactly one finite decimal in the interval 0 to 1, representing relevance to ED boarding or boarding-attributable crowding. Importantly, our intention was to develop a proof-of-concept methodology, not test performance of specific models. Therefore, we did not attempt to compare models or endorse any particular LLM. Because calibration was not rigorously established, we also treated the numerical output as a relevance score, rather than a true probability.

Scoring and thresholding were separate operations. After scoring, candidate thresholds (e.g., 0.5, 0.75, 0.9) to continue to stage 3 were evaluated against human labels (described below), and a human explicitly approved the threshold. This preserved control over the sensitivity-workload trade-off.

#### Stage 3: Source-bound summarization

Stage 3 generated LLM summaries of narratives above the selected threshold. Because each narrative could contain descriptions of multiple patients and concerns unrelated to boarding, this summarization stage allowed a human to quickly identify the most boarding-relevant text and clinical scenario(s) for review. This was a distinct prompt run at temperature 0.2, outputting a concise plain-language vignette, prohibiting unsupported causal language or invented details. Importantly, summaries were intended as an orientation aid for a human reader, not a substitute for the source narrative itself.

#### Human reference sets and evaluation

We manually identified 76 stage 0 records to create an evaluation set. We knew of 9 exemplar citations already human-adjudicated as boarding-associated. From hand-searching similarly tagged records, we identified a convenience sample of 46 additional evaluation records to serve as confusion/look-alike negative examples, describing care concerns similar to those of the boarding cases, except the patient was no longer in the ED. We identified 21 additional ED-related records with similar mechanisms of harm, but the patient was not boarding. All 76 records served as an evaluation set for Stage 1, and the 30 ED-related records were used to evaluate Stage 2. These reference sets were not designed as representative samples. Instead, they served primarily to refine rules and prompts that would mirror expert human intuition, consistent with recommendations for task-specific human evaluation of large language models in health care.^27,28^ ^22,23^ Rules and prompts were versioned with development and holdout records fixed before prompt iteration. Confusion matrices, precision, recall, specificity, and F1 score were calculated with Wilson 95% confidence intervals.

#### Reproducibility and technical stack

Analysis was conducted within a restricted-internet JupyterHub enclave hosted by CMS with curated package repositories and Python 3.11+ support. All processing logic was executed within the enclave, with code versioning, artifact management, and immutable release snapshots. Internal deployment code is not released because it is specific to agency infrastructure and security patterns. However, Supporting Information provides environment-neutral data contracts, logic, and adaptation checklists to replicate the method in another compliant environment. Results will, by definition, be stochastic. The source narratives were existing public administrative records, not products of human subjects research.

## Results

The stage 1 detector selected all 30 human-labeled ED records and incorrectly included 5 of 46 records labeled not ED. The resulting confusion matrix was 30 true positives (TP), 5 false positives (FP), no false negatives (FN), and 41 true negatives (TN). Precision was 0.857 (95% confidence interval [CI], 0.706-0.937), recall was 1.000 (95% CI, 0.886-1.000), specificity was 0.891 (95% CI, 0.770-0.953), and the F1 score was 0.923. Applied to the entire corpus, the stage 1 gate selected 27,665 records (9.9%) as likely pertaining to ED care.

Only stage 1 gate-selected text was eligible for stage 2 model processing, which produced relevance scores ranging from 0.00 to 1.00 (median 0.10, interquartile range 0.10 to 0.20). Figure 2 depicts the cumulative distribution function plot, wherein 1,737 records had a score ≥0.7, and 608 had a score ≥0.8.

**Figure 2.**
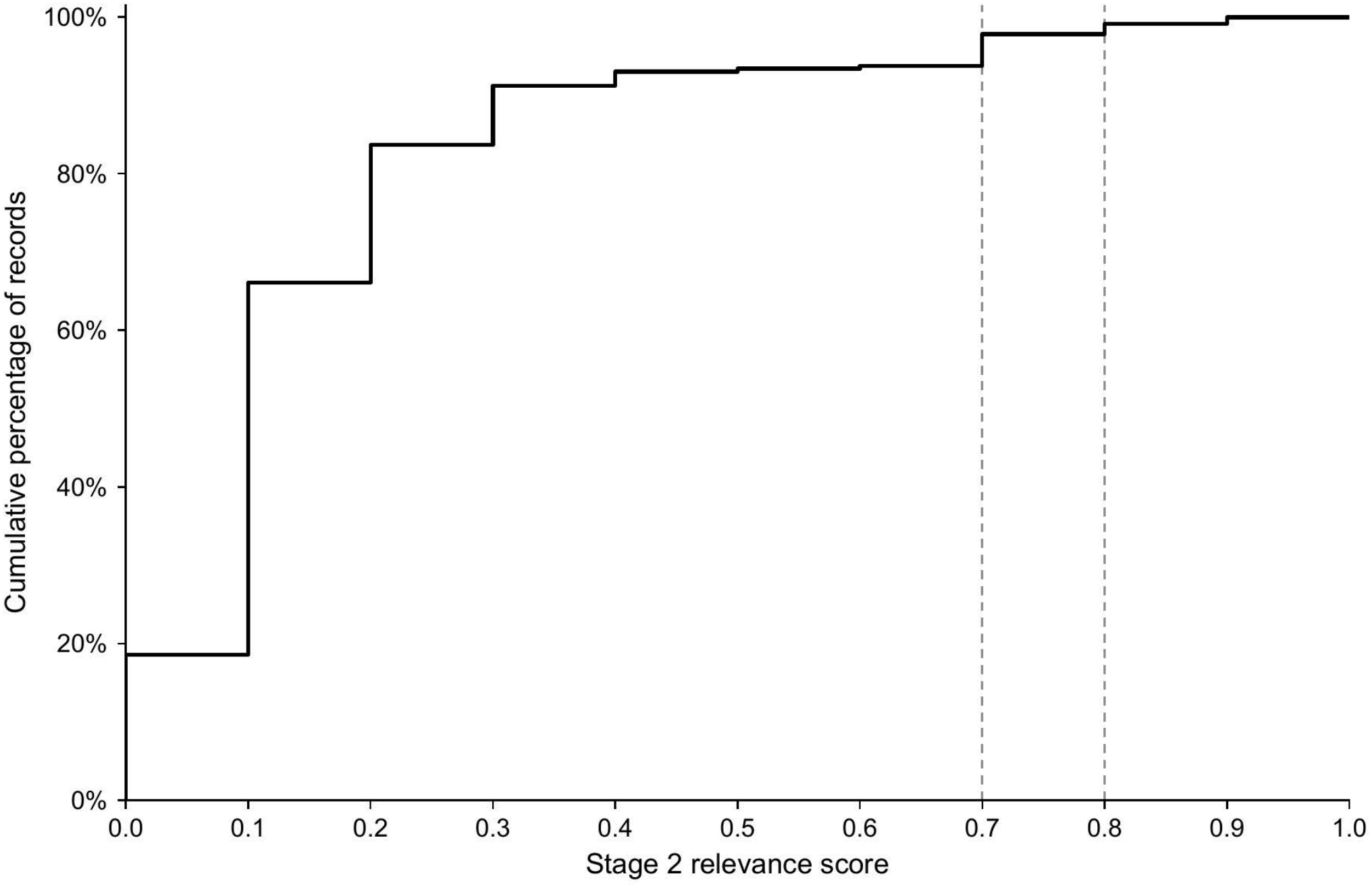
Cumulative distribution of stage 2 relevance scores. Among 27,652 successfully scored stage 1 ED-selected records. Dashed lines indicate thresholds of 0.7 and 0.8; 1,737 and 608 records scored at or above these thresholds, respectively. ED: emergency department

Applied to the 30 human-labeled ED records (9 boarding, 21 non-boarding), stage 2 with a 0.8 threshold yielded TP 5, FP 0, FN 4, and TN 21. (The other 46 look-alike negatives used to evaluate Stage 1 were not used to evaluate Stage 2 because they were already known to not represent an ED setting.) Stage 2 precision was 1.000 (95% CI, 0.566-1.000; no non-boarding evaluation record was scored at or above 0.8), while recall was 0.556 (95% CI, 0.267-0.811), resulting in F1 0.714 and overall accuracy 0.867. Where the stage 1 gate favored high recall at the cost of some false positives, this stage 2 threshold behaved conservatively, reserving higher scores for situations in which boarding-associated harms were unambiguous.

Final stage 3 summarization was applied to 21 records from 2025 with relevance scores ≥0.9 to demonstrate feasibility for orienting a human reviewer to the portion of the narrative seemingly most applicable to the concept of boarding. While evaluation of the LLM-generated summaries themselves was not a focus of this project, we observed during prompt development that summaries of records with lower relevance scores (0.65-0.89) tended to center on descriptions of high-harm events and attenuate the linkage to boarding. Narratives with higher scores (≥0.9) tended to produce summaries aligned with how human experts might characterize the events.

## Discussion

This study contributes an architecture for analyzing an unusually detailed public regulatory corpus. The key methodological choice is not the use of a particular model or application to a specific question (e.g., boarding). Instead, the critical design features are human-gating and the separation of ingestion, interpretable deterministic screening, constrained model scoring, analyst-controlled thresholding, and source-bound summarization. This pipeline complements, rather than replaces, prior CMS 2567-based research. Structured citation fields remain appropriate for estimating rates, comparing providers or states, and evaluating trends. Manual narrative coding remains the reference approach when nuanced interpretation is the primary task. This multi-gate design addresses the middle problem: producing a manageable, auditable record set from hundreds of thousands of heterogeneous source records, while retaining the original text for later human interpretation.

The same architecture could examine other topics where narratives may describe a concept in varied terms and/or within different structured regulatory tags. For example, delirium, care transitions, failure to rescue (delayed recognition or action when patients deteriorate), medication management, and many other concerns may benefit from multi-gate analysis. This approach might also permit fusion of regulatory enforcement data with sources traditionally used to investigate fraud, waste, and abuse. At minimum, each new application would require a label ontology and deterministic vocabulary (stage 1) and an effective scoring prompt (stage 2). Ideally, analyses would also include a human-labeled reference set, refined score definition, threshold evaluation, and summarization instructions (stage 3). This method is best suited to discovery and review prioritization; it is not designed to infer causality or adjudicate compliance.

The public-interest implications are broader than a conventional informatics application. Health services researchers, state survey and licensure agencies, hospitals, consumer organizations, and journalists can use this source-traceable method to identify patterns and/or particular cases of interest and then quickly inspect the underlying public documents. CMS acknowledged the value of public-facing tools built from CMS-2567 data when hospital and nursing home reports were first posted online,^4^ and distributed analytics may create positive externalities when actors know that enforcement data is transparently available. Downstream work products should preserve links to the source narrative, distinguish surveyor findings from analyst interpretation, and require human verification of model-generated summaries before publication. Importantly, this pipeline’s scores, thresholds, and summaries are tools to help find and prioritize records for human review. Model outputs are not compliance determinations. Only CMS can determine whether a provider is out of compliance.

Several limitations constrain interpretation. First, the human reference set was small, developmental, manually constructed, and convenience sampled. We did not estimate interrater reliability or attempt to create a comprehensive evaluation set. Instead, our intention was to quickly identify opportunities for improvement in rules and prompts, similar to how an experienced human analyst might intuit. Confidence intervals are correspondingly wide. Second, no final holdout or end-to-end performance estimate is reported for model scoring or synthesis. The numeric output was not calibrated and should not be called a probability. Third, the exemplar involved one policy question in hospitals; transfer to another provider type or construct would require new labels and evaluation. Like all applications of LLMs, results are non-deterministic and sensitive to model version and prompts. Fourth, deficiency records represent noncompliance detected, documented, and cited through a survey process. They do not measure the national incidence or prevalence of an event, and absence of a citation is not evidence that the event did not occur. Documentation practices, narrative structure, survey activity, and data completeness may vary over time and across jurisdictions. This is precisely the reason LLM-based scoring in stage 2 was helpful. However, the results are by definition stochastic. Finally, models and infrastructure are changing rapidly. Newer decision models and other advances in the field could quickly reshape this approach. The multi-gate approach may also not be required if directly ingesting the entire dataset becomes more cost-effective. Prompting best practices will likely evolve. Future proprietary and open-source projects may further alter NLP paradigms.

To our knowledge, this is the first detailed environment-neutral specification for a multi-gate analysis workflow applied to CMS’s new downloadable QCOR statement-of-deficiency text extracts. The boarding exemplar shows that a deterministic-first, human-gated workflow can make public deficiency narratives more usable without treating LLMs as unverified search engines or analytic decision makers. More rigorous validation of model-dependent stages is a next scientific step.

## Data and Materials Availability

Hospital QCOR statement of deficiency data are publicly available through CMS report views and downloadable extracts.^2^ The Supporting Information provides an environment-neutral implementation specification. The agency-specific deployment code is not publicly released.

## Data Availability

Hospital QCOR statement of deficiency data are publicly available through CMS report views and
downloadable extracts

https://qcor.cms.gov

## Acknowledgments/Disclosures

The authors are employed by their respective agencies of the federal government and performed the work in their official capacities. The authors otherwise declare no conflicts of interest. No funding to report.

## Supporting Information

## Appendix S1. Environment-Neutral Specification

### S1.1 Design principles

- Narrow before every model call. A low-cost, interpretable gate reduces the corpus before any model-dependent step.
- Preserve source fidelity. Retain the original source fields and narrative components; transformations create new fields rather than overwriting source text.
- Separate tasks and approvals. Ingestion, deterministic selection, numeric scoring, threshold selection, and synthesis are distinct artifacts with distinct controls.
- Treat model outputs as assistive. Numeric scores support triage, and source-bound summaries support orientation; neither is a regulatory finding or adjudication.

### S1.2 Minimum source and provenance contract

Accept a locally obtained CMS QCOR XLSX extract. Record the source filename, provider type, sheet name, download or data-cut date, byte size, SHA-256 checksum, row count, source-column count, and ordered narrative components used to assemble the canonical deficiency_text field. Preserve every original source column. Generate a deterministic source_row_id from stable source content and propagate it through every output. Write one canonical Parquet artifact per sheet with adjacent machine-readable metadata.

Downstream stages must verify the upstream checksum before reuse.

### S1.3 Canonical data contract

**source_row_id:** Stable deterministic identifier derived from source content; never model-generated.

**source_filename / source_sha256:** Exact input filename and SHA-256 checksum.

**data_cut_date / download_date:** Date identifying the refresh analyzed.

**provider_type / sheet_name / source_row_number:** Location within the source extract.

**survey identifiers:** CMS Certification Number, survey event identifier, survey date, survey type, and deficiency tag when present.

**narrative_components:** Ordered source fields used to construct the analytic text.

**deficiency_text:** Canonical concatenation of source narrative components without semantic rewriting.

**schema_version:** Version of the canonical data contract shared between stages.

**stage-specific fields:** Selection status, rule identifiers, model status, score, threshold status, summary status, and human review fields added without deleting source fields.

### S1.4 Deterministic gate specification

Use a local tokenizer and sentencizer (spaCy blank English pipeline), with case-insensitive phrase and token matching followed by context guards. For the ED exemplar, we used the following complete positive-term inventory; singular and plural forms are listed explicitly:

- **Setting terms:** emergency department; emergency departments; emergency dept; emergency depts; emergency room; emergency rooms; emergency center; emergency centers; emergency centre; emergency centres; emergency care center; emergency care centers; emergency care centre; emergency care centres; emergency service; emergency services; emergency unit; emergency units; emergency treatment area; emergency treatment areas; emergency case; emergency cases.
- **Regulatory terms:** EMTALA; medical screening examination; medical screening examinations; medical screening exam; medical screening exams; medical screening evaluation; medical screening evaluations; MSE; MSEs; dedicated emergency department; dedicated emergency departments; DED; emergency medical condition; emergency medical conditions; EMC; central log; emergency patient transfer; emergency patient transfers; emergency transfer; emergency transfers.
- **Abbreviations:** ED; ER; EDs; ERs; E.D.; E.R.; E.D.S; E.R.S. An additional location pattern matches *in, into, to, at, from,* or *through*, optionally followed by *the*, before these abbreviations.

Require each retained ED match to occur in a concrete patient passage. Patient references comprise **patient, individual, child, infant, patients, individuals, children,** and **infants**, plus numbered identifiers beginning with **P, PT,** or **PTS** (case-insensitive; optional period and number-sign/possessive notation). Singular references qualify unless immediately followed by a generic modifier: **access, care, education, experience, flow, information, policy, policies, population, populations, procedure, procedures, protocol, protocols, record, records, right, rights, safety, satisfaction, service,** or **services**. Plural references require either an immediately preceding number or **both, each, multiple, several, these, those, two, three, four, five, six, seven, eight, nine, ten**, or a number or **arrived, had, presented, received, reported, returned, stated, was, were** within the next five nonpunctuation, nonspace tokens. Exclude patient-word references with **no** or **without** among the preceding two such tokens. Patient context may extend across sentences to the nearest preceding or following qualifying reference, provided no recognized paragraph or section boundary intervenes.

The gate contains no boarding, holding, waiting, duration, or bed terms. Emit selection status, rule version, matched rule identifiers, and source_row_id. Archive the versioned implementation, including tokenizer behavior and patient-identifier, negation, and section-boundary expressions, to support exact replication. Before promotion, compare the gate with a completed, versioned human reference set. Report true positives, false positives, false negatives, true negatives, precision, recall, specificity, F1 score, exclusions, rule version, reference-set version, and both artifact checksums. Record a reviewer decision before selected records become eligible for model processing.

### S1.5 Numeric screening contract

Send only deterministic-gate records. Send the source identifier and canonical text, never the full source universe or human label. Use a versioned prompt that requests exactly one finite decimal in [0,1], a fixed temperature, a bounded worker pool, resumable checkpoints, and sanitized item-level errors. Define the score semantics in the prompt. Unless calibration is established, describe the output as a relevance score or model-estimated likelihood rather than a probability.

Parse the complete response as a finite decimal. Values outside [0,1] may be rejected or clamped according to a prespecified rule. After one malformed successful response, make at most one corrective numeric-only request. Preserve a null score and error status if the response remains invalid; do not recode the failure as zero. Record model identifier and provider, prompt filename/version/hash, temperature, worker count, input/output checksums, estimated and observed token use, retry count, stop reason, timing, and error code.

### S1.6 Threshold evaluation and source-bound synthesis

Keep score generation separate from threshold selection. Evaluate candidate thresholds against a distinct completed human subset and report the exact subset version, model and prompt configuration, excluded failures, confusion counts, sensitivity, specificity, predictive values, review-queue size, and confidence intervals. Bind human approval to the score artifact checksum and exact threshold before sending selected records to synthesis.

Use a different, versioned synthesis prompt. Require source-bound language, prohibit unsupported causal claims and invented detail, and instruct the model to acknowledge uncertainty or missing information. Render source identifiers, model metadata, and reviewer feedback outside generated text. Preserve human corrections as review data, not automatic prompt changes. A prompt revision creates a new artifact version and triggers re-evaluation.

### S1.7 Minimum Run JSON Manifest and Provenance Fields

• Source
  ○ source filename
  ○ provider type and report page
  ○ data-cut/download date
  ○ byte size
  ○ SHA-256 checksum
  ○ sheet names
  ○ row and source-column counts
  ○ ordered narrative components
• Environment
  ○ operating system/container identifier
  ○ Python version
  ○ library names and versions
  ○ timezone
  ○ locale/encoding
  ○ hardware or managed-service region when relevant
• Stage 0
  ○ schema version
  ○ Parquet engine/version
  ○ output paths
  ○ row counts by sheet
  ○ output checksums
• Stage 1
  ○ ruleset name/version/hash
  ○ matcher/tokenizer configuration
  ○ selected count
  ○ matched rule IDs
  ○ reference-set version/checksum
  ○ confusion counts and metrics
• Stage 2
  ○ model provider and identifier
  ○ service/API version
  ○ prompt filename/version/hash
  ○ temperature and other decoding parameters
  ○ worker count
  ○ checkpoint location
  ○ token estimates/usage
  ○ item-level status and retries
  ○ input/output checksums
• Threshold
  ○ candidate thresholds and metrics
  ○ selected threshold
  ○ expected queue size and token cost
  ○ validation subset version/checksum
  ○ reviewer decision and timestamp
• Stage 3
  ○ separate prompt version/hash
  ○ input queue checksum
  ○ model configuration
  ○ summary status
  ○ source identifier rendered outside model text
  ○ human review status and feedback

### S1.8 Pseudocode

source = ingest_workbook(local_xlsx)

canonical = write_parquet_with_metadata(source, stable_ids=True, checksums=True)

verify(canonical.source_checksum, canonical.schema_version)

selected = deterministic_gate(canonical, versioned_rules)

gate_metrics = evaluate(selected, completed_human_setting_labels)

require_approval(selected.checksum, gate_metrics, rules_version)

scores = numeric_score(selected, versioned_numeric_prompt, fixed_model_config)

threshold_metrics = evaluate_thresholds(scores, completed_human_outcome_labels)

threshold = require_approval(scores.checksum, threshold_metrics, workload)

queue = apply_threshold(scores, threshold)

summaries = source_bound_synthesis(queue, separate_versioned_prompt)

require_human_verification(summaries, original_narratives)

export_review_artifact(summaries, source_ids, provenance, approvals)

## Appendix S2. Adaptation Checklist and Non-boarding Examples

### S2.1 Checklist for a new QCOR question

- State the research question, provider type, timeframe, unit of analysis, and intended output.
- Define a label ontology that separates setting, phenomenon, consequence, and uncertainty where needed.
- Build a question-specific deterministic gate and prespecify ambiguous, negated, administrative, and nonclinical exclusions.
- Construct and complete a human reference set; document sampling, reviewer training, adjudication, and reference-set version.
- Define the numeric score semantics and how thresholds will trade sensitivity against review burden.
- Freeze development and holdout partitions before iterative prompt or rule tuning.
- Version rules, prompts, model configuration, schema, and outputs; record hashes and checksums.
- Require a human approval at each promotion boundary and invalidate approvals after any upstream change.
- Evaluate the final gate, threshold, and end-to-end review queue on holdout data.
- Review every generated summary against the source narrative before dissemination.
- Report corpus limitations: citations are detected and documented noncompliance, not the incidence of all events.
- Do not reuse prior project’s terms, thresholds, or performance estimates without new labels and validation.

### S2.2 Illustrative questions amenable to this approach

These examples demonstrate modularity and applicability to other constructs.

**Discharge planning and care transitions:** Which cited narratives describe failures to arrange post-acute services, communicate with receiving clinicians, reconcile medications, or provide required discharge information?

**Medication management and infection prevention:** Which narratives describe repeated breakdowns in medication monitoring, antimicrobial stewardship, isolation, hand hygiene, or environmental infection controls?

**Recognition, escalation, and failure to rescue:** Which narratives describe delayed recognition of deterioration, delayed physician notification, failure to activate emergency response, or delayed transfer to a higher level of care?

**Patient rights and restrictive interventions:** Which narratives describe restraints, seclusion, abuse, neglect, informed-consent failures, or failures to honor advance directives?

## Appendix S3. Evaluation Equations and Threshold Protocol

### S3.1 Confusion-matrix definitions

Precision = TP / (TP + FP)

Recall (sensitivity) = TP / (TP + FN)

Specificity = TN / (TN + FP)

F1 = 2 x (precision x recall) / (precision + recall)

Confidence intervals quantify binomial uncertainty within this developmental set; they do not correct for nonprobability selection or label error.

### S3.2 Threshold-evaluation protocol

- Freeze the score artifact and its model/prompt configuration before evaluating thresholds.
- Exclude null model failures from metric denominators only when prespecified; report the number and reason separately.
- For each candidate threshold, report TP, FP, FN, TN, sensitivity, specificity, positive predictive value, negative predictive value, F1, and review-queue size.
- Plot or tabulate sensitivity against expected human review volume. Choose the threshold according to the stated use case, not solely the maximum F1.
- Evaluate the selected threshold once on the frozen holdout set. Do not tune further on the holdout; a revision creates a new development cycle.
- Evaluate end-to-end yield: the proportion of source records retained at each gate, model failure rates, human-confirmed relevance in the final queue, and synthesis error categories.
- For source-bound vignettes, use multiple reviewers where feasible and report factual support, omission, unsupported inference, clarity, and reviewer agreement.

## References

1. Centers for Medicare & Medicaid Services. Certification & Compliance. Accessed 08/20/2026, https://www.cms.gov/medicare/health-safety-standards/certification-compliance

2. Centers for Medicare & Medicaid Services. Quality, Certification and Oversight Reports. Accessed 08/20/2026, https://qcor.cms.gov/

3. Centers for Medicare & Medicaid Services. Release of CMS-2567: Statement of Deficiencies and Plan of Correction. QSO-25-19-All. Accessed 10/28/2026, https://www.cms.gov/medicare/health-safety-standards/quality-safety-oversight-general-information/policy-memos/policy-memos-states-and-cms-locations/release-cms-2567-statement-deficiencies-and-plan-correction

4. Centers for Medicare & Medicaid Services. Access to Statements of Deficiencies (CMS-2567) on the Web for Skilled Nursing Facilities, Nursing Facilities, Hospitals, & Critical Access Hospitals. Survey and Certification Letter 13–21-ALL. Accessed 10/28/2026, https://www.cms.gov/medicare/provider-enrollment-and-certification/surveycertificationgeninfo/policy-and-memos-to-states-and-regions-items/survey-and-cert-letter-13-21

5. Centers for Medicare & Medicaid Services. State Operations Manual, CMS Publication 100-07. Accessed 08/20/2026, https://www.cms.gov/Regulations-and-Guidance/Guidance/Manuals/Internet-Only-Manuals-IOMs-Items/CMS1201984

6. Harrington C, Woolhandler S, Mullan J, Carrillo H, Himmelstein DU. Does investor ownership of nursing homes compromise the quality of care? American Journal of Public Health. 2001;91(9):1452–1455. doi:10.2105/AJPH.91.9.1452

7. Konetzka RT, Yi D, Norton EC, Kilpatrick KE. Effects of Medicare payment changes on nursing home staffing and deficiencies. Health Services Research. 2004;39(3):463–488. doi:10.1111/j.1475-6773.2004.00240.x

8. Wang X, Gammonley D, Bender F. Civil money penalty enforcement actions for quality deficiencies in nursing homes. Gerontologist. 2020;60(5):868–877. doi:10.1093/geront/gnz180

9. Stevenson DG, Cheng AK. Nursing home oversight during the COVID-19 pandemic. Journal of the American Geriatrics Society. 2021;69(4):850–860. doi:10.1111/jgs.17047

10. Wesson KW, Donohoe KL, Patterson JA. CMS Mega-Rule update and the status of pharmacy-related deficiencies in nursing homes. Journal of Applied Gerontology. 2021;40(11):1617–1627. doi:10.1177/0733464820967589

11. Antognini JF. Hospital surveys by the Centers for Medicare and Medicaid Services: an analysis of more than 34,000 deficiencies. Journal of Patient Safety. 2021;17(4):e274–e279. doi:10.1097/PTS.0000000000000588

12. Skinner RJ, Stevenson DG. Nursing home oversight trends during COVID-19 and the current survey backlog in the United States. Journal of Aging & Social Policy. 2024;36(6):1529–1543. doi:10.1080/08959420.2024.2384335

13. Gai J, Sharma H, Kaskie B, Jogerst GJ. Evaluating the effect of National Background Check Program on nursing home deficiency citations. Health Services Research. 2026;61(2):e70108. doi:10.1111/1475-6773.70108

14. U. S. Government Accountability Office. Nursing Homes: Improved Oversight Needed to Better Protect Residents From Abuse, GAO-19-433. U.S. Government Accountability Office. https://www.gao.gov/products/gao-19-433

15. Dellefield M, Batz B, Verkaaik C, Carter D, Madrigal C. Avoidable deaths—nursing practice failures to honor advanced directives in SNFs—a national sample. Innovation in Aging. 2020;4(Suppl 1):87–88. doi:10.1093/geroni/igaa057.289

16. Dellefield ME, Madrigal CB, Verkaaik C, Close J. Nursing surveillance and immediate jeopardy in Veteran Health Administration community living centers unannounced survey program 2018 to 2019. Nursing Outlook. 2021;69(2):182–192. doi:10.1016/j.outlook.2020.11.002

17. Yoon JM, Trinkoff AM, Galik E. Deficiency citations on inappropriate psychotropics use related to care for behavioral symptoms of dementia. Journal of the American Medical Directors Association. 2022;23(11):1772–1779. doi:10.1016/j.jamda.2022.04.006

18. Kelly S, Kaehny M, Powell MC. Learning from nursing home infection prevention and control citations during the COVID-19 pandemic. Journal of Gerontological Nursing. 2023;49(2):36–42. doi:10.3928/00989134-20230106-06

19. Dellefield M, Madrigal C. Content analysis—nursing home statements of deficiencies as quality improvement innovation. Innovation in Aging. 2024;8(Suppl 1):1351. doi:10.1093/geroni/igae098.4309

20. Longobardi I, Mortimore EF, Bonner A, Diaz A, Selander-Cass B, Kramer I. A new opportunity for nursing home oversight: unlocking system-level 2567 data with natural language processing. Public Policy & Aging Report. 2026;36(1):24–29. doi:10.1093/ppar/prag001

21. Basu S. Data from: Nursing-Home CMS-2567 Deficiency Findings: an open dataset (Dark Health Data). 2026;Version 0.4.2. doi:10.5281/zenodo.20663450

22. Michael SS, Bruna S, Sessums LL. Building a public-private partnership to confront the emergency department boarding crisis. Health Affairs Scholar. 2025;3(4):qxaf014. doi:10.1093/haschl/qxaf014

23. Dowling MK, Farmer S, Dixit S. Patient and staff safety implications of emergency department boarding: a systematic review. Health Affairs Scholar. 2026;4(5):qxag084. doi:10.1093/haschl/qxag084

24. Institute of Medicine. Hospital-Based Emergency Care: At the Breaking Point. 2007. The National Academies Press (Washington, DC). 10.17226/11621

25. Explosion AI. spaCy: industrial-strength natural language processing in Python. Accessed 08/20/2026, https://spacy.io/

26. Amazon Web Services. Converse API reference. Amazon Bedrock User Guide. Accessed 08/20/2026, https://docs.aws.amazon.com/bedrock/latest/userguide/conversation-inference.html

27. Tam TYC, Sivarajkumar S, Kapoor S. A framework for human evaluation of large language models in healthcare derived from literature review. NPJ Digital Medicine. 2024;7:258. doi:10.1038/s41746-024-01258-7

28. Singhal K, Azizi S, Tu T. Large language models encode clinical knowledge. Nature. 2023;620:172–180. doi:10.1038/s41586-023-06291-2

